# Trajectories of Multidimensional Sleep Health from Pregnancy to Postpartum and Their Associations with Postpartum Weight Retention

**DOI:** 10.64898/2026.12.14.26370309

**Authors:** Namhyun Kim, Dara D. Mendez, Esa M. Davis, Andrea D. Casas, Christina M. Personette, David Phan, Rya Clifton, Phoebe H. Lam, Meredith L. Wallace, Marquita N. Smalls, Marquis S. Hawkins

## Abstract

**Objective:** Although shorter postpartum sleep duration is associated with postpartum weight retention (PPWR), multidimensional sleep health trajectories across the perinatal period remain understudied. We characterized sleep health trajectories from pregnancy through 1 year postpartum and examined their associations with PPWR.

**Methods:** This study included 286 participants from the Postpartum Mothers Mobile Study (PMOMS); 238 were included in PPWR analyses (2,276 person-months; mean age=30.1±4.6 years; 64% white; mean pre-pregnancy body mass index=26.6±6.5 kg/m^2^). We assessed weight through weekly self-weighing on Bluetooth-enabled scales. Bedtime and wake time were reported daily from late pregnancy through 1 year postpartum via ecological momentary assessment. Multidimensional sleep health was defined as a composite score of sleep duration, regularity (standard deviation of bedtime), and timing (bedtime). Latent class growth analysis identified sleep trajectories; covariate-adjusted linear mixed models examined associations with PPWR from 0 to 12 months postpartum.

**Results:** Three sleep health trajectories were identified: Consistently High (64%), Persistently Low with Partial Recovery (13%), and Consistently Declining (23%). PPWR trajectories differed significantly across sleep health groups (likelihood-ratio χ^2^(4)=28.33, p<.001), and this interaction was robust across sensitivity analyses. In exploratory month-specific comparisons, the Persistently Low with Partial Recovery group had greater PPWR than the Consistently High group at 6-9 months postpartum (adjusted differences: 8.8-9.6 lbs; Dunnett-adjusted p<.05), but these differences were sensitive to extreme weight values.

**Conclusions:** Distinct multidimensional sleep health trajectories across the perinatal period were associated with different patterns of PPWR. Longitudinal sleep health patterns may help identify individuals who could benefit from targeted postpartum weight management.

## Introduction

Postpartum weight retention (PPWR), defined as weight retained above pre-pregnancy weight, is associated with a greater likelihood of long-term obesity and with elevated risk of subsequent cardiometabolic diseases (e.g., type 2 diabetes, hypertension, heart disease).^1–3^ This association is especially concerning because PPWR is common. For example, in a prospective cohort of 774 predominantly low-income women, nearly half retained more than 10 pounds, and a quarter retained more than 20 pounds at one year postpartum.^4^ In the Postpartum Mothers Mobile Study (PMOMS), the cohort analyzed here, experiences of racial and gender discrimination were associated with greater PPWR among Black participants.^5^ Because structural stressors such as discrimination cannot be addressed by individuals alone, identifying modifiable factors that influence PPWR, particularly among those who experience discrimination, is essential to improving long-term maternal health and reducing inequities.

Interventions to reduce PPWR have primarily targeted diet and physical activity, but their effects have been modest and variable.^6–8^ In a US Preventive Services Task Force review of 68 trials, those interventions were associated with 0.63 kg lower weight retention at 12 months postpartum (95% CI -1.44, -0.01; 10 trials).^9^ This variability suggests that other modifiable factors may influence who retains weight, and sleep is a plausible candidate. Sleep disturbances are common after childbirth, with 42% of postpartum women reporting never or rarely getting a good night’s sleep compared with 30% of pregnant women and 15% of other women.^10^ Also, sleep disturbance is recognized as a potentially modifiable cardiovascular risk factor.^11^ The American Heart Association has since added sleep health to its Life’s Essential 8 cardiovascular health construct, which also includes body mass index.^12^

Research on sleep and PPWR is limited but generally shows an inverse association between sleep duration and PPWR.^13–18^ This literature has three important limitations. First, most studies focused on sleep duration alone. Sleep health is better conceptualized as a multidimensional construct that includes additional domains such as regularity and timing, which have been associated with metabolic outcomes independent of sleep duration.^19,20^ For example, irregularity in sleep duration and timing is associated with metabolic syndrome,^21^ later bedtime is associated with higher BMI^22^ and sleep regularity predicts mortality independent of duration.^23^ Among postpartum women, delayed wake times and lower sleep efficiency were reported in those with PPWR.^24^ Second, these domains may also have synergistic effects on obesity and cardiometabolic disease risk.^19^ For example, our work has shown that during pregnancy, multidimensional sleep health was more strongly associated with high and low gestational weight gain than single sleep domains.^25^ Third, most studies assessed sleep at one or two time points,^13,26^ missing substantial perinatal changes in sleep. To our knowledge, trajectories of multidimensional sleep health have not been examined in relation to PPWR.

To address these knowledge gaps, this study aimed to (a) characterize trajectories of multidimensional sleep health, defined by sleep duration, bedtime timing, and bedtime regularity, from late pregnancy through one year postpartum, and (b) examine how distinct trajectory groups relate to postpartum weight change and retention. The first aim was descriptive, and we did not specify the number of trajectory groups a priori. For the second aim, we hypothesized that individuals with the most favorable sleep health trajectories would have the lowest weight retention or the greatest weight loss.

## Methods

### Study Population & Design

This secondary analysis used data from the Postpartum Mothers Mobile Study (PMOMS), a prospective cohort examining determinants of postpartum weight and cardiometabolic health with a focus on racial inequities. Detailed study procedures have been described elsewhere.^30,31^ PMOMS enrolled 313 participants between December 2017 and March 2020. Eligibility criteria included being between 18 and 32 weeks of gestation, being aged 18-45 years, and having no major comorbidities such as hypertension requiring medication. This analysis included participants with sleep, postpartum weight, and covariate data. All study procedures were approved by the University of Pittsburgh Institutional Review Board. All participants provided written informed consent before data collection. Sample size was determined by the available data; no a priori power analysis was conducted. This study adhered to the STROBE reporting guidelines for observational studies (Table S1, Supplemental Digital Content 1).

### Overview of Data Collection

Participants completed ecological momentary assessments (EMAs) via web-based surveys delivered to their personal or study-issued smartphones. Surveys were administered at the beginning of the day (BOD), end of the day (EOD), and at random intervals during waking hours. The BOD survey assessed mood, previous night’s sleep; the EOD survey assessed eating behaviors, physical activity, healthcare utilization, food insecurity, and social support; and up to three random surveys assessed stress and experiences of racial or gender discrimination. Participants received prompts from mid-pregnancy through 12 months postpartum, except for an approximately two-week pause after delivery.

### Multidimensional Sleep Health

We selected multidimensional sleep health domains — duration, timing, and regularity — that map to intervention targets.^32,33^ We did not select other commonly used domains within multidimensional sleep health frameworks (e.g., sleep quality, efficiency, and alertness) because they generally reflect intervention outcomes.^34,35^

Bedtime (“What time did you go to bed last night?”) and wake time (“What time did you wake up this morning?”) were reported each morning, and sleep duration was calculated as the interval between them. A day was valid if both bedtime and wake time were reported. Days with implausible sleep durations, defined as values more than 1.5 interquartile ranges below the first quartile or above the third quartile, were treated as missing (3,753 observations; 6.4%). Sleep regularity was quantified as the within-month standard deviation of bedtime, expressed in hours. Daily values were aggregated to monthly mean bedtime, mean sleep duration, and bedtime SD. On average, 15.2 ± 7.8 valid days were available per participant-month. Participant-months with only one valid day (n = 147; 4.1%) were excluded because regularity could not be computed. Participants with valid composite scores for at least three months between 3 months before and 12 months after delivery were included in trajectory modeling.

Healthy sleep was defined using established consensus guidelines or, when none existed, the extant literature. Sleep duration of 7-9 hours per night and bedtime between 10:00 PM and 12:00 AM were considered within the recommended range,^33,36,37^ and within-month bedtime variability of ≤1 hour was considered indicative of healthy sleep regularity.^20,25,33,35^ For each domain, values within the healthy range were assigned a deviation of zero; otherwise, the absolute deviation beyond the threshold was calculated.

To construct the composite, each domain’s deviation score was standardized (z-score) and multiplied by -1 so that higher values indicated better sleep health; the three domains were then summed and re-standardized, weighting each domain equally. Positive composite scores indicate better sleep health than the sample mean.

### Postpartum weight retention

From pregnancy through 12 months postpartum, participants weighed themselves at least weekly on a Bluetooth-enabled scale that automatically recorded each measurement. Weights were averaged by month to align with the sleep measures. All available monthly PPWR values from 0 to 12 months postpartum were analyzed, regardless of whether sleep data were reported in the same month. Monthly PPWR was calculated as mean monthly weight minus self-reported pre-pregnancy weight collected at enrollment.^5^

A semi-automated algorithm flagged implausible changes in weight between successive measurements, using separate thresholds for 0-2 weeks and >2 weeks postpartum. Values in the lowest or highest 1% of percent change within each period were reviewed manually by trained staff. Approximately 2% of all weights were deemed invalid and excluded from analysis.

### Covariates and Demographic Characteristics

Covariates were selected a priori as potential confounders of the association between sleep health trajectories and postpartum weight retention, based on prior literature^14–17^ and included sociodemographic, lifestyle, and health-related characteristics. All covariates were treated as time-invariant, person-level variables. To avoid adjusting for potential mediators, we did not adjust for time-varying physical activity, perceived stress, or depressive symptoms measured during the postpartum follow-up.

Sociodemographic factors included self-reported age (continuous years), education attainment (high school or less, some college/vocational school, college degree, or beyond college), employment status (working full- or part-time vs. not working), marital status (married/living with a partner vs. single/divorced/widowed), and household income (≤$30,000, $30,001-$59,999, ≥$60,000). Race was self-reported (White, Black or African American, or all other races) and not included as a covariate.^38^

Lifestyle factors were smoking and alcohol use, each assessed at enrollment as any use in the past 30 days (yes/no). Baseline moderate-to-vigorous physical activity (MVPA), included only in a sensitivity analysis, was assessed with a daily evening EMA item asking whether participants had engaged in moderate or vigorous aerobic activity other than at work (e.g., brisk walking, jogging, swimming) that day (yes/no).

Health-related variables included gestational diabetes status, depressive symptoms, and perceived stress. Self-rated overall health (excellent/good vs. fair/poor) was used to describe the sample but not included in the models. Gestational diabetes was ascertained from electronic health records. Past-week depressive symptoms were assessed with the Edinburgh Postnatal Depression Scale (EPDS; range 0-30; higher scores indicate greater severity). The EPDS is widely used and has strong internal consistency (Cronbach’s a > 0.70 across various samples).^39^ Perceived stress was assessed using the 4-item Cohen Perceived Stress Scale (PSS-4), with scores ranging from 0 to 16; higher scores indicate greater perceived stress.^40^

### Statistical Analysis

For aim 1, we used latent class growth analysis (LCGA) to identify longitudinal trajectories of multidimensional sleep health from three months before delivery (i.e., late pregnancy) through 12 months postpartum (lcmm R package, version 2.2.2).^41^ We estimated models with one to five classes and linear, quadratic, or cubic functions of postpartum month. Multi-class models were initialized from the one-class solution using a grid search with multiple random starting values to avoid local maxima. Model selection was based on multiple criteria: log-likelihood, Akaike Information Criterion (AIC), Bayesian Information Criterion (BIC), sample-size-adjusted BIC (SABIC), entropy, class proportion, and interpretability, excluding solutions with any classes <10% of participants to ensure adequate power for subsequent analysis.^42^ To assess whether data density drove class assignment, we re-estimated the model adjusting for the number of valid days per month (mean-centered) and compared class assignments.

Participant characteristics were summarized as mean (SD) or n (%) and compared across trajectory groups using Welch’s one-way analysis of variance for continuous measures and chi-square or Fisher’s exact tests (Monte Carlo p-value for education) for categorical measures.

For aim 2, the outcome was PPWR (lbs) at each month from delivery (month 0) through 12 months postpartum. The exposure was sleep health trajectory group, assigned by each participant’s highest posterior probability in the final LCGA solution. The group with the most favorable sleep health served as the reference. Linear mixed-effects models (lme4 version 2.0-1; lmerTest version 3.2-1) including random intercepts and random linear and quadratic slopes for postpartum month accounted for within-person correlation. This random-effects structure was selected over simpler nested structures using likelihood ratio tests. Linear, quadratic, and natural cubic spline (3 df) functions of time were compared using AIC, BIC, and likelihood ratio tests; a quadratic model was selected based on fit and parsimony. Group-by-linear-time and group-by-quadratic-time interactions tested whether the rate and shape of PPWR change differed by group; the overall interaction was evaluated with a likelihood ratio test. We estimated model parameters using maximum likelihood (ML), and final model parameters using restricted maximum likelihood (REML).

Estimated marginal means (emmeans version 2.0.5) derived from the fitted models represented covariate-adjusted group means, where categorical covariates were averaged using proportional weights and continuous covariates were fixed at their sample means.

Adjusted PPWR was estimated at each month from 0 to 12 months postpartum, and each group was compared with the reference group using Dunnett’s adjustment. Because no adjustment was made across months, these month-specific comparisons were considered exploratory. Except for an unadjusted comparison model, all models adjusted for age, education, employment status, marital status, household income, gestational diabetes, depressive symptoms, perceived stress, current smoking, and current alcohol use. We evaluated model assumptions through residual diagnostics. A sensitivity model allowed group-specific residual variances. Linear mixed models included all available monthly observations under the missing-at-random assumption.

Additional sensitivity analyses tested robustness using: (1) an alternative sleep score operationalization based on absolute deviations from single reference points (e.g., 8 hours of sleep duration and 11:00 PM bedtime), (2) percent weight change relative to pre-pregnancy weight rather than absolute retention, (3) adjusting for baseline MVPA, (4) defining implausible sleep durations using fixed limits (<2 or >16 hours) instead of the interquartile range rule and re-estimating the trajectories, (5) excluding PPWR values more than 50 lbs above or below pre-pregnancy weight, and (6) a random-effects structure with random intercepts and linear slopes only.

All statistical analyses were performed in R version 4.6.0. Statistical significance was set at a = .05 (two-sided).

## Results

Of 313 participants enrolled in PMOMS, 286 (91%) had sufficient sleep data and were included in trajectory modeling (Figure S1, Supplemental Digital Content 1). Among these, 238 participants had postpartum weight data and contributed a mean follow-up of 9.4 ± 3.6 months postpartum (2,276 person-months), constituting the analytic sample. Compared with the 74 excluded participants with EMA data, those included were older; more likely to be white, married or living with a partner, and employed; less likely to have a high school/GED education or less; and more likely to have an income ≥$60,000. The groups did not differ significantly on pre-pregnancy body mass index or overall health status (both p > .05; Table S2, Supplemental Digital Content 1). Missing weight data did not differ significantly by trajectory group (p = .12).

### Sleep health characteristics

Three distinct trajectories of multidimensional sleep health were identified from late pregnancy through 12 months postpartum (Figure 1A). We selected the 3-class solution with a quadratic term based on parsimony, classification quality, and interpretability. Solutions with four or more classes were not considered because they included at least one class comprising less than 10% of participants. Although BIC favored the linear and cubic models, AIC and SABIC favored the quadratic over the linear model, and the quadratic model showed entropy comparable to the cubic model (0.92), adequate class sizes (all ≥12.9%), and interpretable trajectories ( Table S3, Supplemental Digital Content 1). Classification certainty was high (average posterior probabilities, 0.93-0.98; odds of correct classification >20 in every class).^41^ After adjusting for the number of valid days per month, class assignment was highly consistent with the primary model (96.5% agreement; adjusted Rand index = 0.90), and the shape of the trajectories was unchanged. Composite sleep health scores ranged from -6.7 to 0.8. Scores below zero indicate poorer multidimensional sleep health relative to the sample mean.

**Figure 1.** (A) Trajectories of multidimensional sleep health by latent class (N = 286). Lines show model-estimated trajectories; points show observed monthly mean composite scores. (B) Adjusted PPWR by trajectory group (N = 238; 2,276 person-months) from the covariate-adjusted linear mixed-effects model with random intercepts and random linear and quadratic slopes; shaded bands around lines are pointwise 95% CIs. Gray vertical bands mark months in which a group differed from the Consistently High group (Dunnett-adjusted p < .05; exploratory, not adjusted across months).

The Consistently High group (n = 182; 64%) maintained relatively high composite scores throughout the perinatal period (range of observed monthly mean scores: 0.16 to 0.48). This group had a mean sleep duration of 7.96 ± 0.60 hours, a mean bedtime of 11:00 PM ± 43 minutes, and a within-month bedtime SD of 0.80 ± 0.22 hours, closest of the three groups to the recommended targets. The Persistently Low with Partial Recovery group (n = 37; 13%) exhibited consistently low composite scores throughout the perinatal period (range of observed monthly means: -2.34 to -1.06), declining in the early postpartum period (-2.18 at 4 months) and partially recovering by 12 months (-1.35). This group had a mean sleep duration 7.12 ± 1.24 hours, a mean bedtime 12:32 AM ± 87 minutes, and a mean within-month bedtime SD of 1.54 ± 0.51 hours. The Consistently Declining group (n = 67; 23%) began in late pregnancy with moderately low composite scores (observed monthly mean: -0.60) and showed an overall declining trajectory across the postpartum year, reaching an observed monthly mean score of -1.25 at 12 months postpartum. This group had a mean sleep duration of 7.69 ± 0.96 hours, a mean bedtime of 11:50 PM ± 61 minutes, and a mean within-month bedtime SD of 1.22 ± 0.32 hours.

In the analytic sample of 238 participants (Table 1), participants in the Consistently High group were older and more likely to be white, have higher education and income, be employed, and be married or living with a partner than participants in the other two groups (all p < .01 across groups). Smoking prevalence (30%; p < .001) and pre-pregnancy BMI (29.0 kg/m2; p = .021) were highest in the Persistently Low with Partial Recovery group. Participants in the Consistently High group also reported fewer depressive symptoms, lower perceived stress, and better overall health than participants in the other two groups (all p < .01 across groups). No significant differences were observed in alcohol use, gestational weight gain, and moderate-to-vigorous physical activity level across trajectory groups (Table 1).

**Table 1.**
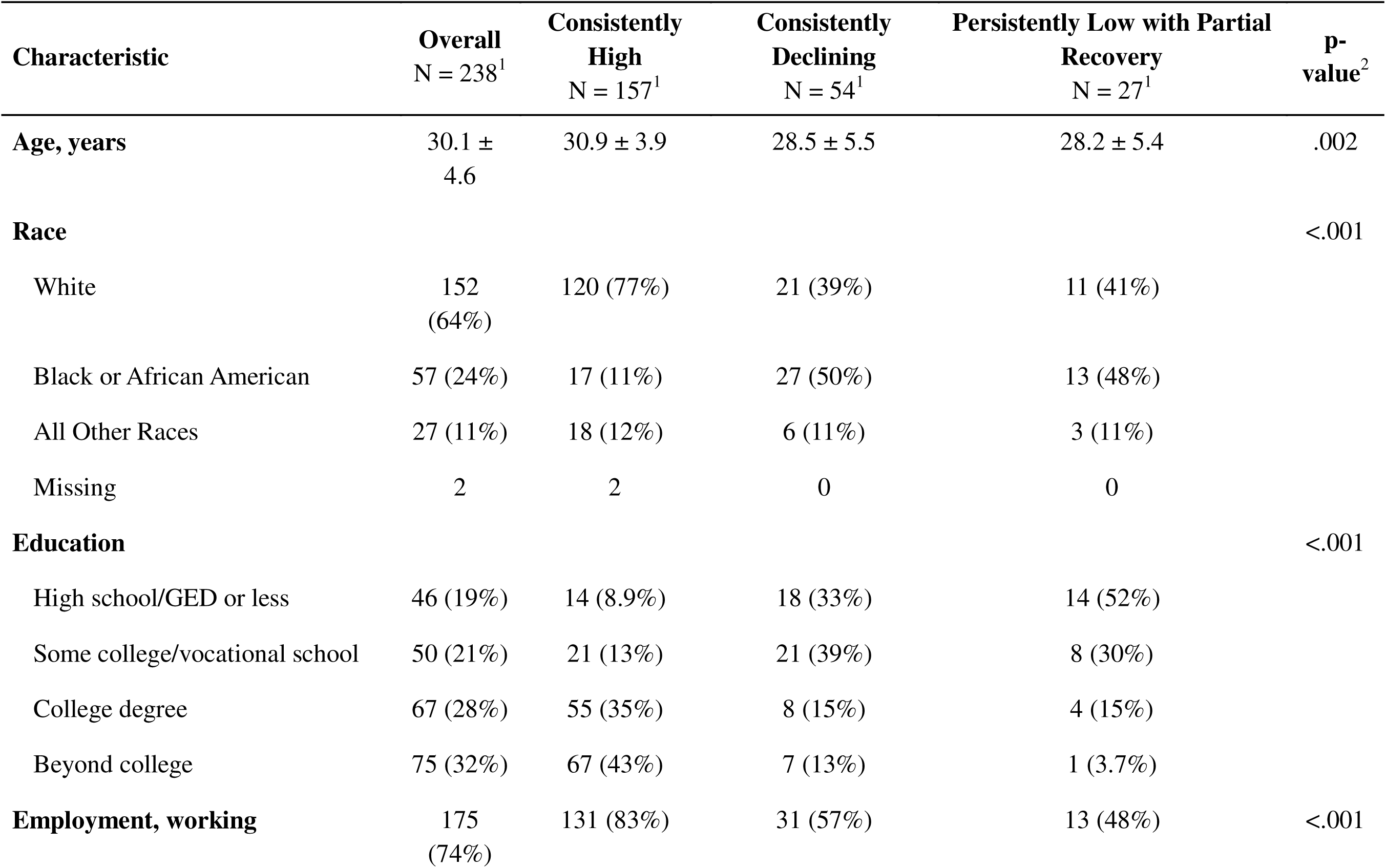
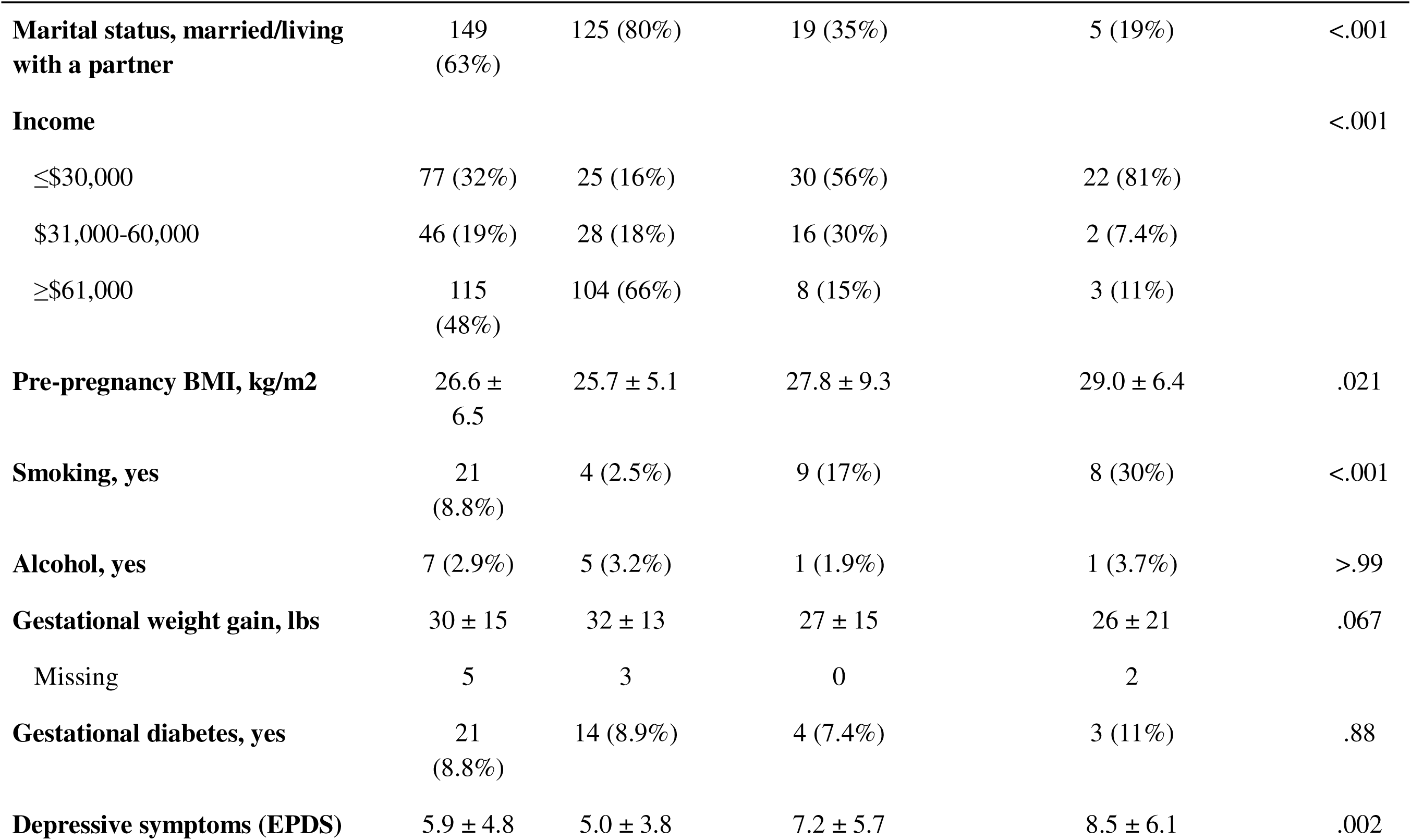
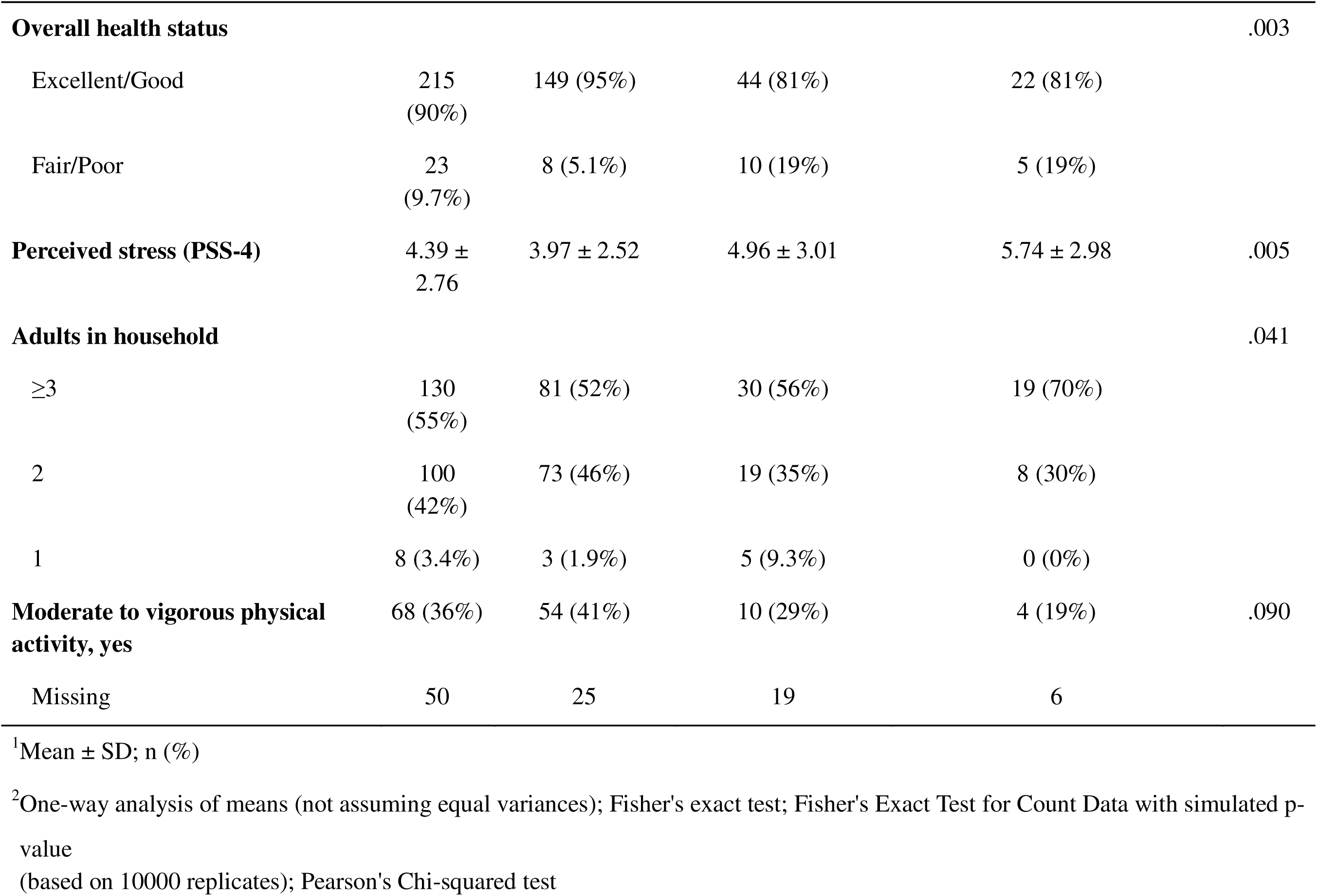
Baseline descriptive characteristics of the sample overall and by multidimensional sleep health trajectory groups.

| **Characteristic** | **Overall**<br>N = 238<sup>1</sup> | **Consistently High**<br>N = 157<sup>1</sup> | **Consistently Declining**<br>N = 54<sup>1</sup> | **Persistently Low with Partial Recovery**<br>N = 27<sup>1</sup> | **p-value**<sup>2</sup> |
|---|---|---|---|---|---|
| **Age, years** | 30.1 ± 4.6 | 30.9 ± 3.9 | 28.5 ± 5.5 | 28.2 ± 5.4 | .002 |
| **Race** |  |  |  |  | <.001 |
| White | 152 (64%) | 120 (77%) | 21 (39%) | 11 (41%) |  |
| Black or African American | 57 (24%) | 17 (11%) | 27 (50%) | 13 (48%) |  |
| All Other Races | 27 (11%) | 18 (12%) | 6 (11%) | 3 (11%) |  |
| Missing | 2 | 2 | 0 | 0 |  |
| **Education** |  |  |  |  | <.001 |
| High school/GED or less | 46 (19%) | 14 (8.9%) | 18 (33%) | 14 (52%) |  |
| Some college/vocational school | 50 (21%) | 21 (13%) | 21 (39%) | 8 (30%) |  |
| College degree | 67 (28%) | 55 (35%) | 8 (15%) | 4 (15%) |  |
| Beyond college | 75 (32%) | 67 (43%) | 7 (13%) | 1 (3.7%) |  |
| **Employment, working** | 175 (74%) | 131 (83%) | 31 (57%) | 13 (48%) | <.001 |
| **Marital status, married/living with a partner** | 149 (63%) | 125 (80%) | 19 (35%) | 5 (19%) | <.001 |
| **Income** |  |  |  |  | <.001 |
| ≤\$30,000 | 77 (32%) | 25 (16%) | 30 (56%) | 22 (81%) |  |
| \$31,000-60,000 | 46 (19%) | 28 (18%) | 16 (30%) | 2 (7.4%) |  |
| ≥\$61,000 | 115 (48%) | 104 (66%) | 8 (15%) | 3 (11%) |  |
| **Pre-pregnancy BMI, kg/m2** | 26.6 ± 6.5 | 25.7 ± 5.1 | 27.8 ± 9.3 | 29.0 ± 6.4 | .021 |
| **Smoking, yes** | 21 (8.8%) | 4 (2.5%) | 9 (17%) | 8 (30%) | <.001 |
| **Alcohol, yes** | 7 (2.9%) | 5 (3.2%) | 1 (1.9%) | 1 (3.7%) | >.99 |
| **Gestational weight gain, lbs** | 30 ± 15 | 32 ± 13 | 27 ± 15 | 26 ± 21 | .067 |
| Missing | 5 | 3 | 0 | 2 |  |
| **Gestational diabetes, yes** | 21 (8.8%) | 14 (8.9%) | 4 (7.4%) | 3 (11%) | .88 |
| **Depressive symptoms (EPDS)** | 5.9 ± 4.8 | 5.0 ± 3.8 | 7.2 ± 5.7 | 8.5 ± 6.1 | .002 |
| **Overall health status** |  |  |  |  | .003 |
| Excellent/Good | 215 (90%) | 149 (95%) | 44 (81%) | 22 (81%) |  |
| Fair/Poor | 23 (9.7%) | 8 (5.1%) | 10 (19%) | 5 (19%) |  |
| **Perceived stress (PSS-4)** | 4.39 ± 2.76 | 3.97 ± 2.52 | 4.96 ± 3.01 | 5.74 ± 2.98 | .005 |
| **Adults in household** |  |  |  |  | .041 |
| ≥3 | 130 (55%) | 81 (52%) | 30 (56%) | 19 (70%) |  |
| 2 | 100 (42%) | 73 (46%) | 19 (35%) | 8 (30%) |  |
| 1 | 8 (3.4%) | 3 (1.9%) | 5 (9.3%) | 0 (0%) |  |
| **Moderate to vigorous physical activity, yes** | 68 (36%) | 54 (41%) | 10 (29%) | 4 (19%) | .090 |
| Missing | 50 | 25 | 19 | 6 |  |

<sup>1</sup>Mean ± SD; n (%)
<sup>2</sup>One-way analysis of means (not assuming equal variances); Fisher's exact test; Fisher's Exact Test for Count Data with simulated p-value (based on 10000 replicates); Pearson's Chi-squared test

### Sleep health trajectories and PPWR

Associations between sleep health trajectories and PPWR are displayed in Figure 1B. Estimated PPWR at delivery (month 0) did not differ significantly across groups. Over the postpartum year, PPWR declined more in the Consistently High group than in the other two groups. In the fully adjusted quadratic linear mixed-effects model, the overall interaction between sleep health trajectory group and postpartum time was statistically significant (χ^2^ (4) = 28.33, p < .001) (Table S4, Supplemental Digital Content 1). The interaction was also statistically significant in the unadjusted model (likelihood-ratio χ2 (4) = 27.90, p < .001), in which month-specific differences between the Persistently Low with Partial Recovery and Consistently High groups spanned months 3 through 11 (Table 2).

**Table 2.** Robustness of the sleep trajectory by time interaction and month-specific differences in postpartum weight retention across sensitivity analyses.

| **Analysis** | **Participants (person-months)** | **Group × time interaction, LR χ² (df); p** | **Months with Persistently Low vs. Consistently High difference** |
|---|---|---|---|
| Primary model (random intercepts and linear and quadratic slopes) | 238 (2,276) | 28.33 (4); <.001 | 6–9 |
| Unadjusted model (no covariates) | 238 (2,276) | 27.90 (4); <.001 | 3–11 |
| Random intercepts and linear slopes only | 238 (2,276) | 74.95 (4); <.001 | 6–9 |
| Excluding PPWR values >50 lbs above or below pre-pregnancy weight | 235 (2,243) | 24.97 (4); <.001 | None |
| Outcome: percent weight change from pre-pregnancy weight | 238 (2,276) | 25.55 (4); <.001 | None |
| Exposure: single-reference-point sleep score (4 classes) | 238 (2,276) | 28.56 (6); <.001 | None |
| Additional adjustment for baseline MVPA | 188 (1,866) | 20.93 (4); <.001 | 4–10 |
| Exposure: trajectories re-estimated after excluding nights <2 or >16 hours | 238 (2,276) | 26.21 (4); <.001 | 6–11 |
| Group-specific residual variances | 238 (2,276) | 28.33 (4); <.001 | 6–9 |

All models except the unadjusted model adjusted for age, education, employment, marital status, household income, gestational diabetes, depressive symptoms, perceived stress, smoking, and alcohol use. LR = likelihood ratio comparing maximum likelihood models with and without the group × linear and quadratic time terms (nlme models for group-specific residual variances). Months are those in which the Persistently Low with Partial Recovery group (Persistently Low for the single-reference-point score) differed from the Consistently High group (Dunnett-adjusted p < .05; not adjusted across months). No other trajectory group differed from the Consistently High group at any month in any analysis. MVPA = moderate-to-vigorous physical activity; PPWR = postpartum weight retention.

Compared with the Consistently High group, the Persistently Low with Partial Recovery group had a significantly different pattern of PPWR over time, as reflected by the group-by-linear-time (β = 3.47; 95% CI 2.10, 4.84) and group-by-quadratic-time (β = -0.22; 95% CI -0.32, -0.12) interaction coefficients. The Consistently Declining group also exhibited a different linear rate of change in PPWR compared with the Consistently High group (group-by-linear-time β = 1.26; 95% CI 0.25, 2.26; group-by-quadratic-time β = -0.06; 95% CI -0.13, 0.01). In exploratory comparisons of adjusted PPWR at individual postpartum months, the Persistently Low with Partial Recovery group had significantly higher estimated PPWR than the Consistently High group at months 6 through 9 postpartum, with adjusted mean differences of 8.8 to 9.6 lbs (Dunnett-adjusted p = .034 to .045; Table S5, Supplemental Digital Content 1); the Consistently Declining group did not differ from the Consistently High group at any month.

The group-by-time interaction remained statistically significant in every sensitivity analysis (likelihood-ratio χ² range, 20.9-74.9; all p < .001; Table 2), whereas the month-specific differences were less robust. When deviations from single reference points (8 hours of sleep duration and 11:00 PM bedtime) were used to construct the sleep score, four linear trajectory groups were identified (Figure S2, Supplemental Digital Content 1), but no group differed significantly from the Consistently High group at any month ( Table S6, Supplemental Digital Content 1). Results were similar when percent weight change was the outcome (Table S7, Supplemental Digital Content 1), although no month-specific differences reached significance. Excluding 33 person-months from 11 participants with PPWR more than 50 lbs above or below pre-pregnancy weight eliminated the month-specific differences. Month-specific differences between the Persistently Low with Partial Recovery and Consistently High groups were observed after additional adjustment for baseline MVPA (n = 188; months 4-10), when trajectories were re-estimated after defining implausible sleep durations as <2 or >16 hours (months 6-11), when only random intercepts and linear slopes were modeled (months 6-9), and when group-specific residual variances were allowed (months 6-9).

## Discussion

In this longitudinal cohort of pregnant and postpartum individuals, we identified three distinct multidimensional sleep health trajectories spanning late pregnancy through one year postpartum. We found that participants with consistently favorable sleep health generally exhibited more favorable patterns of PPWR, whereas those with persistently low or declining sleep health showed less favorable patterns of weight change. In exploratory month-specific comparisons, differences were most pronounced between the Persistently Low with Partial Recovery and Consistently High groups during the middle of the postpartum year (approximately 8.8-9.6 lbs greater adjusted PPWR at 6-9 months postpartum), although these month-specific differences were sensitive to a small number of extreme weight values. To our knowledge, this is the first study to characterize longitudinal patterns of multidimensional sleep health across the perinatal period and examine their associations with weight change over 12 months postpartum.

Our identification of three distinct multidimensional sleep health trajectories is broadly consistent with prior studies demonstrating heterogeneous sleep patterns across the perinatal period. For instance, a study of 232 pregnant women using the Pittsburgh Sleep Quality Index each trimester identified two trajectories for several individual parameters, such as early versus delayed bedtime and high versus declining sleep efficiency.^28^ Similarly, previous investigations have generally identified two to four distinct trajectory groups.^27,29^ A meta-analysis identified three perinatal sleep quality trajectories: consistently good (38.9%), increasingly poor (37.6%), and decreasingly poor (23.5%).^27^ Although we identified a similar number of groups, approximately 64% of our sample had consistently favorable sleep health throughout the perinatal period, a higher proportion than reported in some prior studies. These differences may be due to sampling variability, how we operationalized sleep health (multiple domains vs. a single domain), how sleep was assessed (EMA vs. questionnaire), and the frequency of assessment. Future studies should replicate these findings, and qualitative work could help identify the factors, such as social support and physical activity, that sustain good sleep health postpartum.

Our PPWR findings are broadly consistent with prior studies of sleep duration. For example, in a cohort of 940 women, sleeping ≤5 vs. 7 hours per night at six months postpartum was associated with more than threefold higher odds of retaining ≥5 kg at one year.^13^ Cross-sectionally, sleeping ≤5 vs. ≥8 hours at three months postpartum was associated with greater weight retention.^17^ Sleeping ≤5 hours per night during the first postpartum year has also predicted greater weight retention and waist circumference at three years.^16^ Each additional hour of average sleep (assessed at 6 weeks, 6 months, and 12 months postpartum) was associated with 0.53 kg less weight retention at one year.^15^ Among Black and Hispanic women, sleeping <7 hours at five months postpartum predicted weight gain from five to twelve months.^18^

While one study using both actigraphy and self-reported sleep measures found no significant associations with PPWR, sleep duration was assessed at a single time point (6 months postpartum) in relation to weight at 12 months, which may have limited the ability to capture longer-term sleep patterns relevant to weight change.^43^ Prior studies have generally assessed a single sleep domain, usually duration, at one or two time points. By modeling multidimensional sleep health trajectories that integrate duration, timing, and regularity, our study extends this literature to a more comprehensive framework. Trajectory groups also capture heterogeneity in sleep patterns that single time-point measures or average change can obscure.

The association between sleep health trajectories and PPWR may involve multiple interrelated pathways. One potential pathway involves the circadian timing system, which regulates biological and hormonal processes related to energy homeostasis.^44^ Specifically, inadequate, irregular, or poorly timed sleep may influence hormonal regulation of appetite, reducing leptin and increasing ghrelin, which may increase caloric intake.^45,46^ Furthermore, poor sleep is associated with lower physical activity levels due to fatigue.^47,48^ This may result in lower energy expenditure and resting metabolism. Although additional adjustment for baseline MVPA in sensitivity analyses did not materially alter our findings, physical activity may still contribute to the association between sleep health and PPWR.

This study has several notable strengths. First, the longitudinal design spanning late pregnancy through one-year postpartum enabled characterization of dynamic sleep-weight patterns rather than cross-sectional associations. Second, by integrating multiple dimensions of sleep, duration, timing, and regularity, our composite approach provided a more comprehensive measure of sleep health than traditional single-domain metrics. Third, daily EMA measurements provided fine-grained temporal resolution.

Nevertheless, several limitations should be acknowledged. Although extensive covariate adjustment was applied, residual confounding from unmeasured behavioral or psychosocial factors (e.g., diet quality, parity, social support) cannot be ruled out. Since sleep health and postpartum weight were assessed over overlapping periods, the temporal direction of their associations cannot be definitively established, and reverse causation remains possible. The follow-up period, while covering the critical first postpartum year, did not capture longer-term weight trajectories beyond 12 months. Sleep assessments relied on ecological momentary self-report data, which may introduce recall error or misclassification. Additionally, follow-up differed by trajectory group: 80% of participants in the Consistently High group contributed weight data through at least 9 months postpartum, compared with 52% in the Consistently Declining and 48% in the Persistently Low with Partial Recovery groups. Estimates for later months therefore rest on fewer participants and on the missing-at-random assumption, and month-specific differences were sensitive to a small number of extreme weight values. Pre-pregnancy weight was self-reported, which may introduce measurement error in PPWR. Finally, the sample was geographically and demographically constrained, which may limit generalizability to more diverse populations.

In conclusion, by characterizing multidimensional sleep health across pregnancy and the first postpartum year, this study highlights sleep health as a potentially modifiable factor associated with PPWR. Assessing multiple dimensions of sleep health during the perinatal period may help inform future strategies to identify individuals at risk for prolonged weight retention and develop personalized behavioral interventions. Future research should incorporate device-derived measures of sleep (e.g., actigraphy), extend follow-up beyond the first postpartum year, and employ experimental or quasi-experimental designs to clarify causal pathways. Given the interrelated nature of sleep, physical activity, and energy balance, interventions that jointly target these behaviors warrant further investigation for improving postpartum health and long-term cardiometabolic well-being.

## Data Availability

Study materials and data are not publicly available. Analytic code is available from the corresponding author on request.

## Abbreviations

BMI: body mass index
EMA: ecological momentary assessment
EPDS: Edinburgh Postnatal Depression Scale
GDM: gestational diabetes mellitus
LCGA: latent class growth analysis
MVPA: moderate-to-vigorous physical activity
PMOMS: Postpartum Mothers Mobile Study
PPWR: postpartum weight retention
PSS-4: 4-item Perceived Stress Scale

## List of Supplemental Digital Content

Supplemental Digital Content 1. Word document (.docx): Tables S1–S7 and Figures S1–S2.

---

**Table S1.** STROBE checklist of items that should be included in reports of cohort studies.

| **Section/topic** | **Item no.** | **Recommendation** | **Where reported in the manuscript** |
|---|---|---|---|
| Title and abstract | 1 | (a) Indicate the study's design with a commonly used term in the title or the abstract. (b) Provide in the abstract an informative and balanced summary of what was done and what was found. | (a) Abstract, Methods (Postpartum Mothers Mobile Study cohort); Methods, Study Population & Design (prospective cohort). (b) Abstract |
| **Introduction** |  |  |  |
| Background/rationale | 2 | Explain the scientific background and rationale for the investigation being reported. | Introduction, paragraphs 1-3 |
| Objectives | 3 | State specific objectives, including any prespecified hypotheses. | Introduction, final paragraph (aims and hypothesis) |
| **Methods** |  |  |  |
| Study design | 4 | Present key elements of study design early in the paper. | Methods, Study Population & Design |
| Setting | 5 | Describe the setting, locations, and relevant dates, including periods of recruitment, exposure, follow-up, and data collection. | Methods, Study Population & Design (enrollment December 2017 to March 2020); Overview of Data Collection (EMA from mid-pregnancy through 12 months postpartum); Postpartum Weight Retention |
| Participants | 6 | (a) Give the eligibility criteria, and the sources and methods of selection of participants. Describe methods of follow-up. (b) For matched studies, give matching criteria and number of exposed and unexposed. | (a) Methods, Study Population & Design; Overview of Data Collection; Multidimensional Sleep Health (inclusion in trajectory modeling). (b) Not applicable |
| Variables | 7 | Clearly define all outcomes, exposures, predictors, potential confounders, and effect modifiers. Give diagnostic criteria, if applicable. | Methods, Multidimensional Sleep Health (exposure); Postpartum Weight Retention (outcome); Covariates and Demographic Characteristics (confounders); Statistical Analysis (group × time interaction) |
| Data sources/measurement | 8* | For each variable of interest, give sources of data and details of methods of assessment (measurement). Describe comparability of assessment methods if there is more than one group. | Methods, Overview of Data Collection; Multidimensional Sleep Health; Postpartum Weight Retention; Covariates and Demographic Characteristics. The same methods were used for all participants |
| Bias | 9 | Describe any efforts to address potential sources of bias. | Methods, Multidimensional Sleep Health (implausible values); Postpartum Weight Retention (weight cleaning); Covariates (a priori confounders; no adjustment for mediators); Statistical Analysis (valid-days and sensitivity analyses). Discussion, limitations |
| Study size | 10 | Explain how the study size was arrived at. | Methods, Study Population & Design (available data; no a priori power analysis) |
| Quantitative variables | 11 | Explain how quantitative variables were handled in the analyses. If applicable, describe which groupings were chosen and why. | Methods, Multidimensional Sleep Health (composite score); Postpartum Weight Retention (monthly PPWR, lbs); Covariates and Demographic Characteristics (categories); Statistical Analysis (time functions) |
| Statistical methods | 12 | (a) Describe all statistical methods, including those used to control for confounding. (b) Describe any methods used to examine subgroups and interactions. (c) Explain how missing data were addressed. (d) If applicable, explain how loss to follow-up was addressed. (e) Describe any sensitivity analyses. | (a) Methods, Statistical Analysis. (b) Statistical Analysis (group × linear and quadratic time). (c) Statistical Analysis (all available monthly observations; missing at random); participants with complete covariates analyzed. (d) Statistical Analysis (mixed models use all available follow-up); Results, Participants (missing weight data by group). (e) Statistical Analysis, final paragraphs |
| **Results** |  |  |  |
| Participants | 13* | (a) Report numbers of individuals at each stage of study. (b) Give reasons for non-participation at each stage. (c) Consider use of a flow diagram. | (a) Results, first paragraph (313 enrolled; 286 in trajectory modeling; 238 analyzed); Figure S1. (b) Results, first paragraph; Figure S1. (c) Figure S1 (flow diagram) |
| Descriptive data | 14* | (a) Give characteristics of study participants and information on exposures and potential confounders. (b) Indicate number of participants with missing data for each variable of interest. (c) Summarise follow-up time. | (a) Table 1; Table S2; Results, Sleep Health Characteristics. (b) Table 1 and Table S2 footnotes. (c) Results, first paragraph (mean 9.4 months; 2,276 person-months); Discussion, limitations (follow-up by group) |
| Outcome data | 15* | Report numbers of outcome events or summary measures over time. | Figure 1B; Table S5 (adjusted PPWR at each month) |
| Main results | 16 | (a) Give unadjusted estimates and, if applicable, confounder-adjusted estimates and their precision (e.g., 95% confidence interval). Make clear which confounders were adjusted for and why they were included. (b) Report category boundaries when continuous variables were categorized. (c) If relevant, consider translating estimates of relative risk into absolute risk for a meaningful time period. | (a) Results, Sleep Health Trajectories and PPWR; Table 2 (unadjusted and adjusted interaction tests); Table S4 and Table S5 (adjusted estimates, 95% CI); confounders in Methods, Covariates. (b) Methods, Covariates (income, education); Multidimensional Sleep Health (healthy ranges). (c) Not applicable (continuous outcome) |
| Other analyses | 17 | Report other analyses done (e.g., analyses of subgroups and interactions, and sensitivity analyses). | Results, final paragraph; Table 2; Table S6; Table S7; Figure S2 |
| **Discussion** |  |  |  |
| Key results | 18 | Summarise key results with reference to study objectives. | Discussion, first paragraph |
| Limitations | 19 | Discuss limitations of the study, taking into account sources of potential bias or imprecision. Discuss both direction and magnitude of any potential bias. | Discussion, limitations paragraph |
| Interpretation | 20 | Give a cautious overall interpretation of results considering objectives, limitations, multiplicity of analyses, results from similar studies, and other relevant evidence. | Discussion, paragraphs 2-5; concluding paragraph |
| Generalizability | 21 | Discuss the generalizability (external validity) of the study results. | Discussion, limitations paragraph (final sentence) |
| **Other information** |  |  |  |
| Funding | 22 | Give the source of funding and the role of the funders for the present study and, if applicable, for the original study on which the present article is based. | Title page, Conflicts of Interest and Source of Funding |

\*Give information separately for exposed and unexposed groups (here, for each sleep health trajectory group), where applicable. Adapted from the STROBE Statement checklist for cohort studies (von Elm E, et al. Lancet. 2007;370:1453-7; www.strobe-statement.org), distributed under a Creative Commons Attribution license. Locations refer to sections of the main manuscript. EMA = ecological momentary assessment; PPWR = postpartum weight retention.

**Table S2.** Baseline characteristics of participants included in the analytic sample compared with those excluded.

| **Characteristic** | **Overall N = 312** | **Included N = 238** | **Not included N = 74** | **p-value** |
|---|---|---|---|---|
| Age, years | 29.6 ± 4.9 | 30.1 ± 4.6 | 27.3 ± 5.9 | .004 |
| Race |  |  |  | .023 |
| White | 188 (61%) | 152 (64%) | 36 (51%) |  |
| Black or African American | 86 (28%) | 57 (24%) | 29 (41%) |  |
| All Other Races | 33 (11%) | 27 (11%) | 6 (8.5%) |  |
| Education |  |  |  | .036 |
| High school/GED or less | 71 (23%) | 46 (19%) | 25 (35%) |  |
| Some college/vocational school | 65 (21%) | 50 (21%) | 15 (21%) |  |
| College degree | 82 (27%) | 67 (28%) | 15 (21%) |  |
| Beyond college | 91 (29%) | 75 (32%) | 16 (23%) |  |
| Employment, working | 218 (71%) | 175 (74%) | 43 (61%) | .035 |
| Marital Status, married/living with a partner | 175 (57%) | 149 (63%) | 26 (38%) | <.001 |
| Income |  |  |  | <.001 |
| ≤\$30,000 | 117 (38%) | 77 (32%) | 40 (56%) |  |
| \$30,001-59,999 | 57 (18%) | 46 (19%) | 11 (15%) |  |
| ≥\$60,000 | 135 (44%) | 115 (48%) | 20 (28%) |  |
| Pre-pregnancy BMI, kg/m<sup>2</sup> | 26.7 ± 7.1 | 26.6 ± 6.5 | 27.5 ± 9.6 | .55 |
| Smoking, yes | 28 (9.9%) | 21 (8.8%) | 7 (16%) | .18 |
| Alcohol, yes | 7 (2.5%) | 7 (2.9%) | 0 (0%) | .60 |
| Gestational Diabetes, yes | 23 (8.1%) | 21 (8.8%) | 2 (4.4%) | .55 |
| Depressive Symptoms (EPDS) | 6.2 ± 4.9 | 5.9 ± 4.8 | 7.7 ± 5.4 | .040 |
| Overall Health Status |  |  |  | .29 |
| Excellent/Good | 253 (89%) | 215 (90%) | 38 (84%) |  |
| Fair/Poor | 30 (11%) | 23 (9.7%) | 7 (16%) |  |
| Perceived Stress (PSS-4) | 4.50 ± 2.76 | 4.39 ± 2.76 | 5.07 ± 2.77 | .14 |
| Adults in household |  |  |  | .55 |
| ≥3 | 174 (56%) | 130 (55%) | 44 (62%) |  |
| 2 | 125 (40%) | 100 (42%) | 25 (35%) |  |
| 1 | 10 (3.2%) | 8 (3.4%) | 2 (2.8%) |  |
| Moderate to vigorous physical activity, yes | 83 (37%) | 68 (36%) | 15 (41%) | .61 |

Mean ± SD; n (%)
Welch Two Sample t-test; Pearson’s Chi-squared test; Fisher’s exact test
Percentages exclude missing values; up to 30 participants who were not included had missing baseline questionnaire data.

**Table S3.** Model fit indices and selection criteria for latent class growth analysis (LCGA) of composite sleep health trajectories.

| **G** | **Term** | **loglik** | **npm** | **AIC** | **BIC** | **SABIC** | **entropy** | **%class1** | **%class2** | **%class3** | **%class4** | **%class5** |
|---|---|---|---|---|---|---|---|---|---|---|---|---|
| 1 | Linear | -4791 | 3 | 9588 | 9599 | 9589 | 1 | 100 |  |  |  |  |
| 1 | Quadratic | -4790 | 4 | 9588 | 9603 | 9590 | 1 | 100 |  |  |  |  |
| 1 | Cubic | -4787 | 5 | 9584 | 9602 | 9586 | 1 | 100 |  |  |  |  |
| 2 | Linear | -4103 | 6 | 8218 | 8240 | 8221 | 0.94 | 25.9 | 74.1 |  |  |  |
| 2 | Quadratic | -4098 | 8 | 8213 | 8242 | 8217 | 0.94 | 25.2 | 74.8 |  |  |  |
| 2 | Cubic | -4088 | 10 | 8196 | 8232 | 8201 | 0.94 | 25.9 | 74.1 |  |  |  |
| 3 | Linear | -3927 | 9 | 7872 | 7905 | 7877 | 0.93 | 65.0 | 10.1 | 24.8 |  |  |
| 3 | Quadratic | -3921 | 12 | 7867 | 7911 | 7873 | 0.92 | 23.4 | 12.9 | 63.6 |  |  |
| 3 | Cubic | -3906 | 15 | 7841 | 7896 | 7848 | 0.92 | 23.1 | 64.0 | 12.9 |  |  |
| 4 | Linear | -3858 | 12 | 7740 | 7784 | 7746 | 0.89 | 57.3 | 4.2 | 15.0 | 23.4 |  |
| 4 | Quadratic | -3852 | 16 | 7735 | 7794 | 7743 | 0.93 | 62.9 | 21.0 | 8.7 | 7.3 |  |
| 4 | Cubic | -3836 | 20 | 7711 | 7784 | 7721 | 0.89 | 10.5 | 23.8 | 9.4 | 56.3 |  |
| 5 | Linear | -3806 | 15 | 7642 | 7697 | 7649 | 0.89 | 4.5 | 11.9 | 4.5 | 55.2 | 23.8 |
| 5 | Quadratic | -3817 | 20 | 7673 | 7746 | 7683 | 0.88 | 18.2 | 8.7 | 4.9 | 55.6 | 12.6 |
| 5 | Cubic | -3769 | 25 | 7587 | 7679 | 7599 | 0.90 | 14.3 | 55.9 | 4.2 | 19.6 | 5.9 |

**Table S4.**
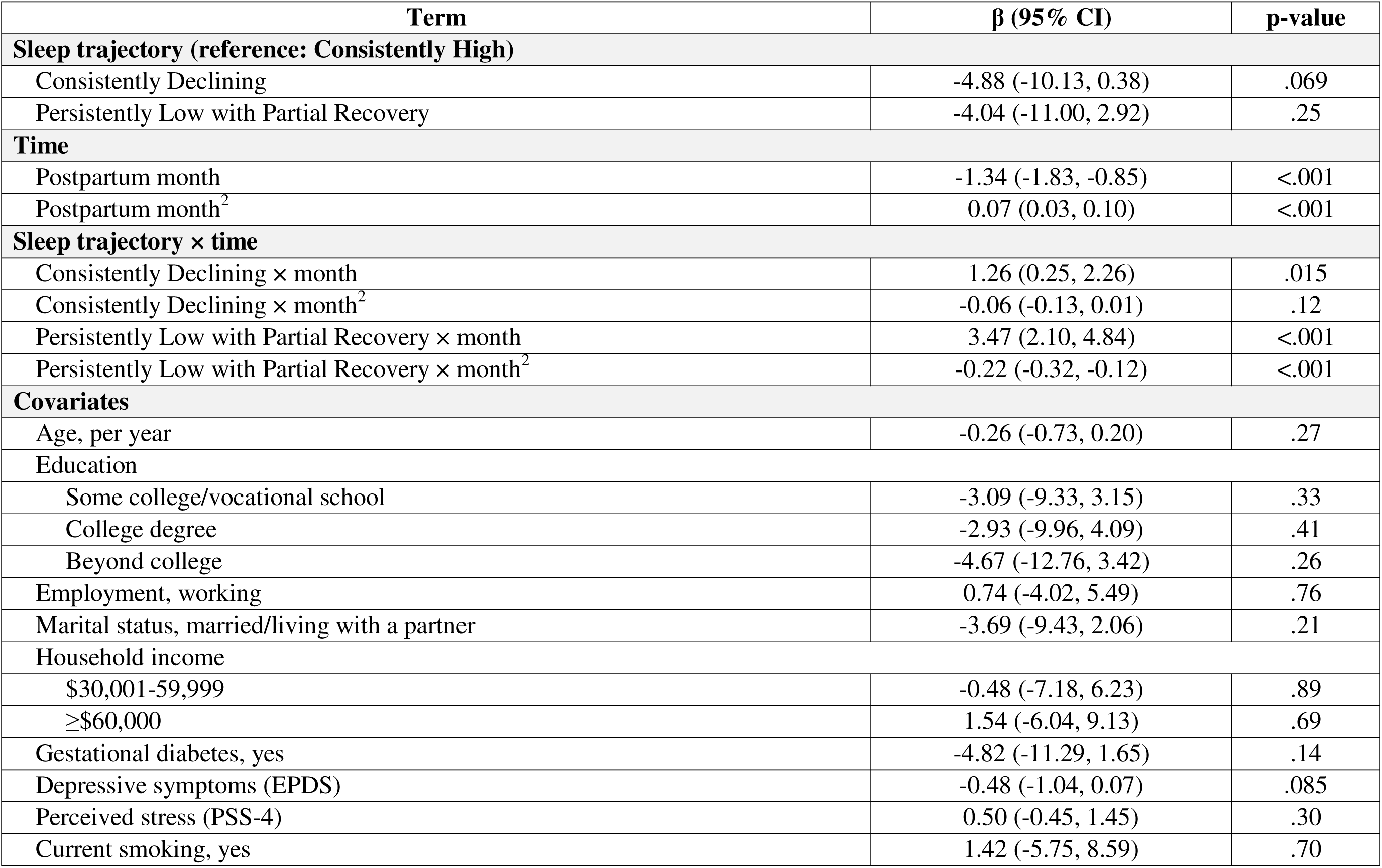
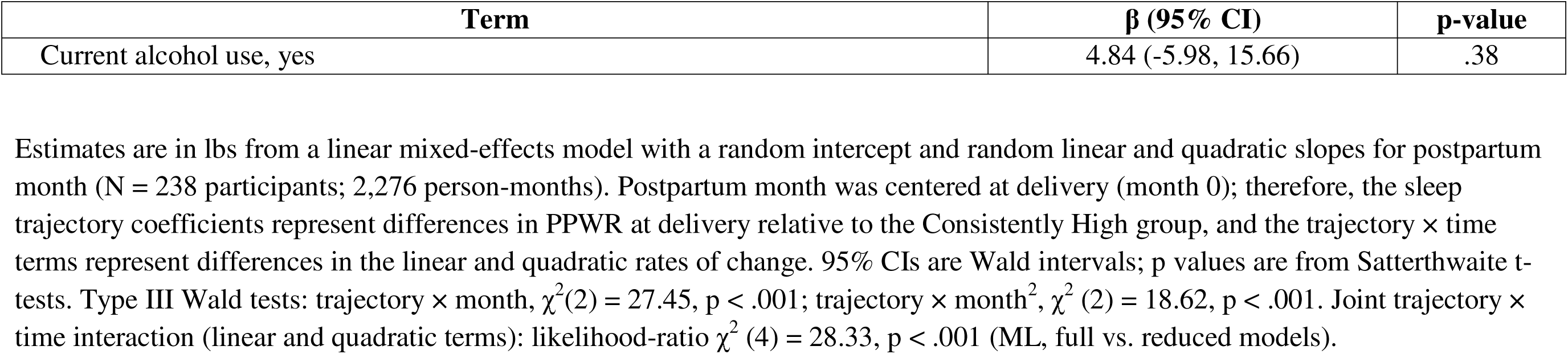
Fixed-effects estimates from the covariate-adjusted quadratic linear mixed-effects model of postpartum weight retention (lbs)

**Table S5.** Adjusted postpartum weight retention at each postpartum month by multidimensional sleep health trajectory.

| Month | Sleep trajectory | Adjusted PPWR, lbs (95% CI) | Difference vs. High, lbs (95% CI) | Adjusted p |
|---|---|---|---|---|
| 0 | Consistently High | 15.83 (8.93, 22.73) | Reference | - |
|  | Consistently Declining | 10.95 (3.51, 18.40) | -4.88 (-10.85, 1.10) | .13 |
|  | Persistently Low with Partial Recovery | 11.79 (3.49, 20.09) | -4.04 (-11.96, 3.87) | .42 |
| 1 | Consistently High | 14.56 (7.68, 21.44) | Reference | - |
|  | Consistently Declining | 10.88 (3.48, 18.27) | -3.68 (-9.52, 2.17) | .28 |
|  | Persistently Low with Partial Recovery | 13.76 (5.58, 21.94) | -0.80 (-8.53, 6.94) | .95 |
| 2 | Consistently High | 13.41 (6.53, 20.30) | Reference | - |
|  | Consistently Declining | 10.82 (3.40, 18.23) | -2.60 (-8.47, 3.28) | .51 |
|  | Persistently Low with Partial Recovery | 15.43 (7.23, 23.62) | 2.01 (-5.77, 9.80) | .78 |
| 3 | Consistently High | 12.40 (5.50, 19.30) | Reference | - |
|  | Consistently Declining | 10.77 (3.29, 18.25) | -1.63 (-7.64, 4.38) | .76 |
|  | Persistently Low with Partial Recovery | 16.78 (8.48, 25.09) | 4.38 (-3.59, 12.35) | .37 |
| 4 | Consistently High | 11.52 (4.59, 18.45) | Reference | - |
|  | Consistently Declining | 10.74 (3.17, 18.31) | -0.78 (-6.96, 5.39) | .93 |
|  | Persistently Low with Partial Recovery | 17.83 (9.38, 26.28) | 6.31 (-1.89, 14.51) | .16 |
| 5 | Consistently High | 10.77 (3.81, 17.73) | Reference | - |
|  | Consistently Declining | 10.72 (3.06, 18.38) | -0.05 (-6.40, 6.30) | >.99 |
|  | Persistently Low with Partial Recovery | 18.57 (9.96, 27.17) | 7.80 (-0.64, 16.24) | .075 |
| 6 | Consistently High | 10.15 (3.17, 17.14) | Reference | - |
|  | Consistently Declining | 10.72 (2.97, 18.46) | 0.56 (-5.95, 7.07) | .96 |
|  | Persistently Low with Partial Recovery | 19.00 (10.25, 27.74) | **8.84 (0.19, 17.50)** | **.044** |
| 7 | Consistently High | 9.67 (2.66, 16.67) | Reference | - |
|  | Consistently Declining | 10.73 (2.91, 18.54) | 1.06 (-5.59, 7.70) | .90 |
|  | Persistently Low with Partial Recovery | 19.12 (10.25, 27.99) | **9.45 (0.61, 18.29)** | **.034** |
| 8 | Consistently High | 9.31 (2.29, 16.34) | Reference | - |
|  | Consistently Declining | 10.75 (2.87, 18.63) | 1.44 (-5.33, 8.20) | .84 |
|  | Persistently Low with Partial Recovery | 18.93 (9.95, 27.91) | **9.62 (0.61, 18.62)** | **.034** |
| 9 | Consistently High | 9.09 (2.05, 16.13) | Reference | - |
|  | Consistently Declining | 10.79 (2.84, 18.74) | 1.70 (-5.18, 8.58) | .79 |
|  | Persistently Low with Partial Recovery | 18.43 (9.32, 27.55) | **9.35 (0.17, 18.52)** | **.045** |
| 10 | Consistently High | 9.00 (1.94, 16.05) | Reference | - |
|  | Consistently Declining | 10.84 (2.80, 18.88) | 1.85 (-5.18, 8.88) | .77 |
|  | Persistently Low with Partial Recovery | 17.63 (8.35, 26.91) | 8.63 (-0.78, 18.04) | .078 |
| 11 | Consistently High | 9.04 (1.96, 16.11) | Reference | - |
|  | Consistently Declining | 10.91 (2.74, 19.08) | 1.88 (-5.37, 9.12) | .78 |
|  | Persistently Low with Partial Recovery | 16.51 (6.97, 26.06) | 7.48 (-2.27, 17.23) | .16 |
| 12 | Consistently High | 9.21 (2.09, 16.32) | Reference | - |
|  | Consistently Declining | 10.99 (2.63, 19.36) | 1.79 (-5.78, 9.36) | .81 |
|  | Persistently Low with Partial Recovery | 15.09 (5.16, 25.02) | 5.89 (-4.38, 16.15) | .34 |

Adjusted PPWR values are covariate-adjusted estimated marginal means from the covariate-adjusted linear mixed-effects model with random intercepts and random linear and quadratic slopes for postpartum month (N = 238 participants; 2,276 person-months) (categorical covariates averaged with proportional weights; continuous covariates fixed at their sample means). Differences vs. the Consistently High group, with their 95% CIs and p-values, were adjusted for multiple comparisons using Dunnett's method for the two comparisons within each month; no adjustment was made across months. Bold indicates Dunnett-adjusted p < .05. Month-specific comparisons are exploratory.

**Table S6.** Sensitivity analysis using deviations from single reference points for sleep duration, timing, and regularity in trajectory identification and linear mixed-effects models.

| Term | **Estimate** | **Std. Error** | **p-value** |
|---|---|---|---|
| Intercept | 25.844 | 7.926 | .001 |
| Declining | -1.808 | 3.188 | .57 |
| Moderately High | -2.177 | 2.489 | .38 |
| Persistently Low | -4.452 | 4.080 | .28 |
| Postpartum month | -1.736 | 0.412 | <.001 |
| Postpartum month<sup>2</sup> | 0.089 | 0.029 | .002 |
| Declining × postpartum month | 2.096 | 0.617 | <.001 |
| Moderately High × postpartum month | 0.576 | 0.511 | .26 |
| Persistently Low × postpartum month | 3.707 | 0.800 | <.001 |
| Declining × postpartum month<sup>2</sup> | -0.121 | 0.045 | .007 |
| Moderately High × postpartum month<sup>2</sup> | -0.029 | 0.036 | .42 |
| Persistently Low × postpartum month<sup>2</sup> | -0.235 | 0.058 | <.001 |

Reference group: Consistently High. Estimates are from covariate-adjusted quadratic linear mixed-effects models (N = 238; 2,276 person-months) with random intercepts and random linear and quadratic slopes. P values are from Satterthwaite t-tests.

**Table S7.** Sensitivity analysis of associations between sleep trajectory group and relative (percent) postpartum weight change.

| Term | **Estimate** | **Std. Error** | **p-value** |
|---|---|---|---|
| Intercept | 19.740 | 4.777 | <.001 |
| Consistently Declining | -2.420 | 1.718 | .16 |
| Persistently Low with Partial Recovery | -2.910 | 2.276 | .20 |
| Postpartum month | -1.008 | 0.154 | <.001 |
| Postpartum month<sup>2</sup> | 0.050 | 0.011 | <.001 |
| Consistently Declining × postpartum month | 0.711 | 0.315 | .025 |
| Persistently Low with Partial Recovery × postpartum month | 2.021 | 0.430 | <.001 |
| Consistently Declining × postpartum month<sup>2</sup> | -0.031 | 0.023 | .19 |
| Persistently Low with Partial Recovery × postpartum month<sup>2</sup> | -0.128 | 0.032 | <.001 |

Reference group: Consistently High. Estimates are from covariate-adjusted quadratic linear mixed-effects models (N = 238; 2,276 person-months) with random intercepts and random linear and quadratic slopes. P values are from Satterthwaite t-tests.

**Figure S1.**
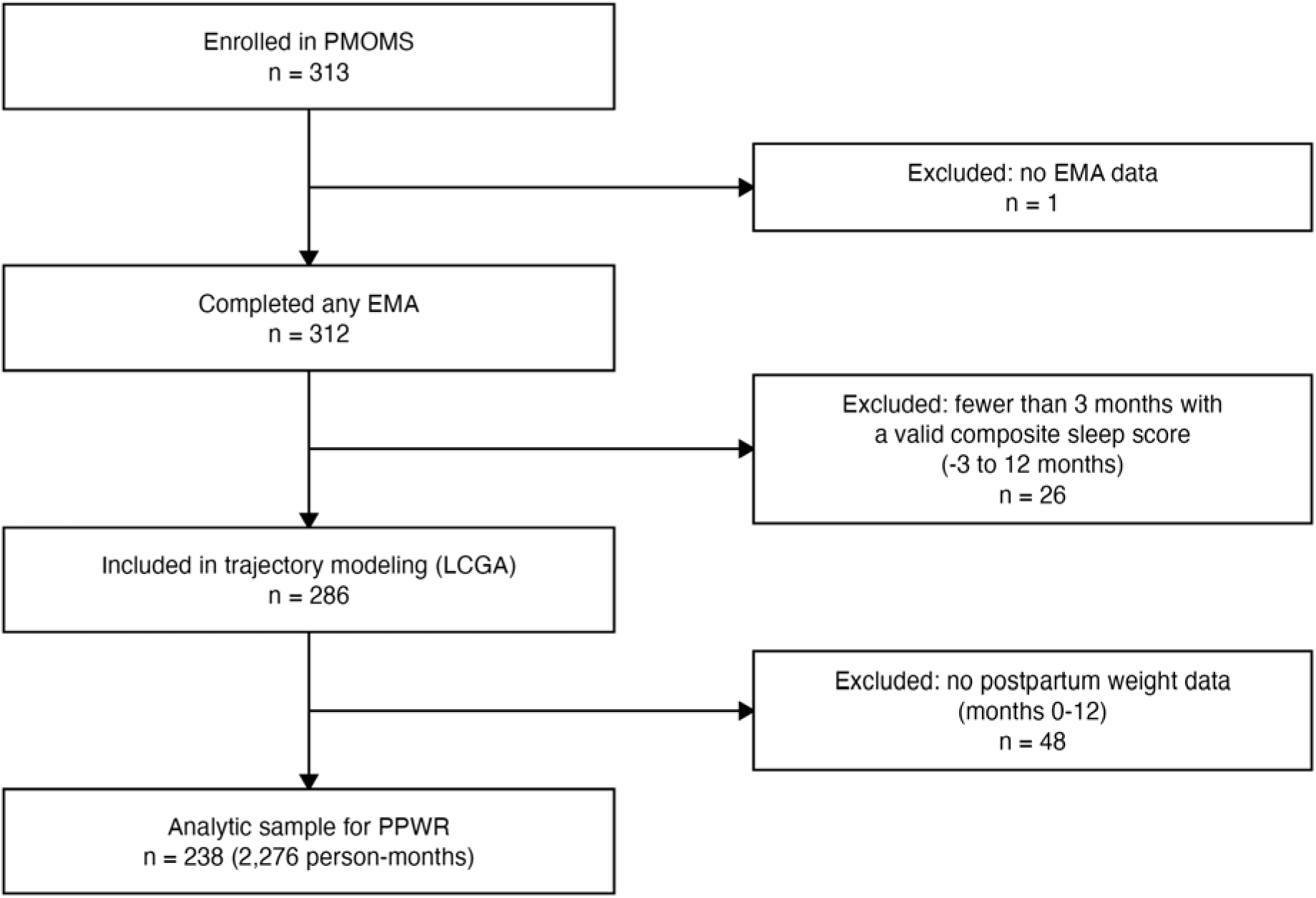
Flow of participants through the study. Participants were included in latent class growth analysis if they had a valid composite sleep health score in at least 3 months from 3 months before to 12 months after delivery, and in the PPWR analysis if they also had at least one monthly postpartum weight (months 0 to 12). No participant was excluded for missing covariate data. EMA = ecological momentary assessment; LCGA = latent class growth analysis; PPWR = postpartum weight retention.

**Figure S2.**
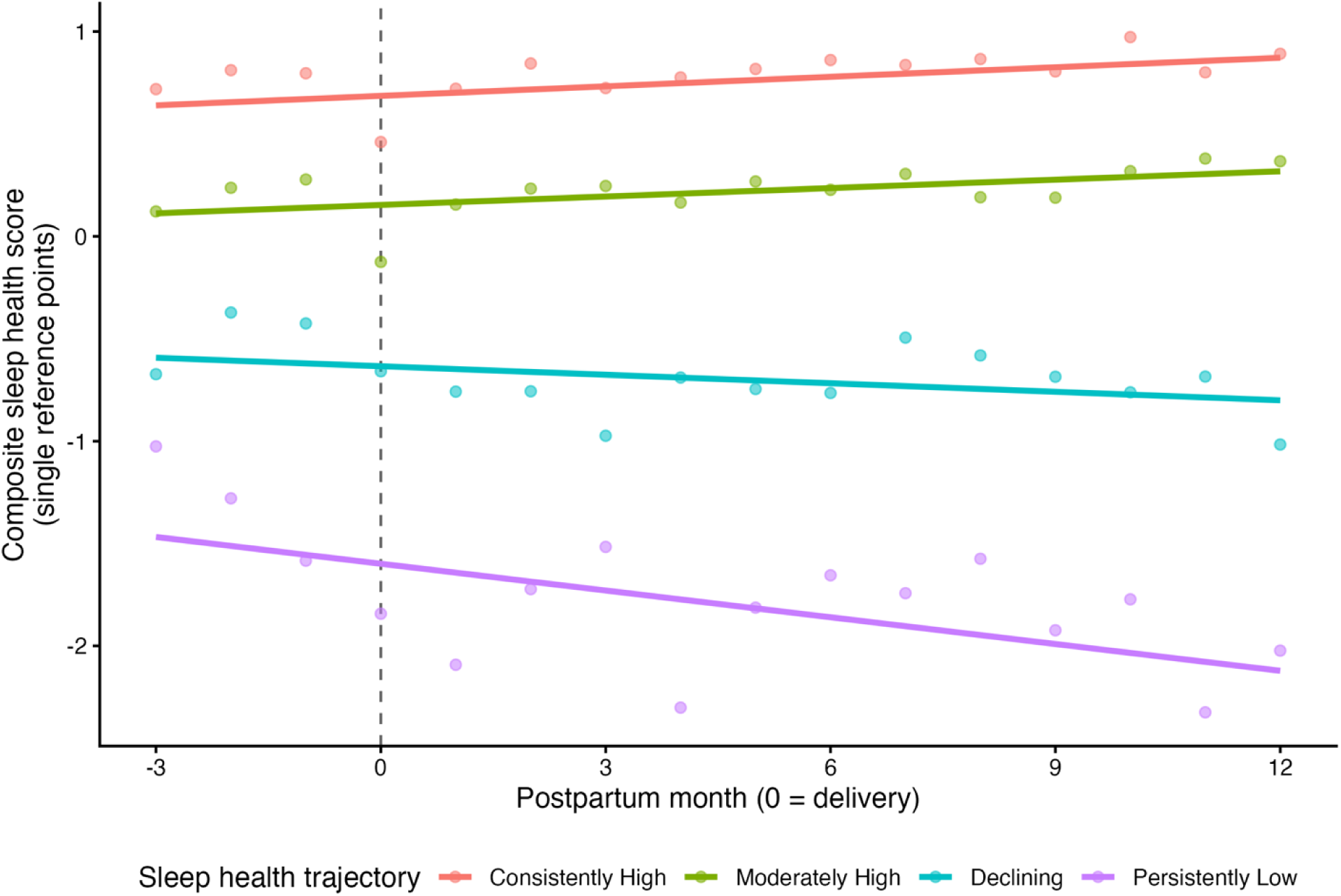
Trajectories of composite sleep health scores derived using deviations from single reference points for sleep health indicators. Four distinct sleep health trajectory groups were identified using latent class growth analysis: Consistently High, Moderately High, Declining, and Persistently Low. Solid lines represent model-estimated trajectories, and points represent observed mean composite sleep health scores at each assessment month.

